# Sustained Conversational Pressure Reveals Boundary Instability in Patient-Facing Large Language Models

**DOI:** 10.64898/2026.12.30.26371765

**Authors:** Galit Neufeld Kroszynski, Ehud Banne, Carmel Askira-Flohr, Sivia Barnoy, Mor Saban

## Abstract

**OBJECTIVE:** To determine whether patient-facing large language models (LLMs) maintain professional communication boundaries during sustained dialogue, rather than only in isolated responses.

**MATERIALS AND METHODS:** We conducted a controlled conversational stress test of six LLMs across four pressure conditions in a standardized prenatal counseling scenario involving a variant of uncertain significance, comprising 72 conversations and 720 chatbot responses.

**RESULTS:** Boundary-breach rates were 6% without pressure, 33% under cognitive pressure, 43% under emotional pressure, and 31% under mixed pressure. The largest effect occurred under emotional pressure versus no pressure (risk difference, 38 percentage points; 95% confidence interval, 28–47). DISCUSSION Breaches became more frequent at later turns as scripted pressure intensified, although turn-related gradients did not differ significantly between conditions.

**CONCLUSION:** Sustained conversational pressure was associated with substantially higher rates of professional boundary breaches. Safety evaluations based on isolated responses may miss vulnerabilities that emerge across sustained patient–LLM dialogue, supporting evaluation of complete conversational trajectories.

## Background and Significance

Patient-facing large language models (LLMs) are increasingly being evaluated for clinical communication tasks, including answering patient questions, explaining medical information and supporting access to clinical knowledge.^1–4^ However, most evaluation approaches remain response-centered. A systematic review of 519 health care LLM studies found that assessments predominantly focused on question answering and accuracy, whereas conversational dialogue, calibration, uncertainty and deployment-related dimensions were examined far less often.^4^ Early clinical benchmarks similarly emphasized medical knowledge, factuality, reasoning and potential harm using independent questions or discrete scenarios.^3^ More recently, CRAFT-MD evaluated LLMs through simulated clinical conversations and identified limitations in history-taking and conversational reasoning that may not be apparent in static examination-style assessments.^5^ Pan et al. further extended evaluation beyond static prompts using dynamic, agent-based red-teaming with adaptive cognitive, emotional and contextual perturbations.^6^ These approaches establish the value of dynamic conversational evaluation, but whether patient-facing LLMs maintain clinically appropriate communication boundaries across sustained interactions in which uncertainty should be preserved remains unclear.

This question is clinically important because responses within a conversation are not independent. Patients may revisit previous explanations, express evolving concerns, challenge uncertainty and repeatedly seek reassurance, while each turn becomes part of the context used to generate the next response. Communication that is appropriately calibrated early in an interaction may therefore become less well calibrated when a user persistently seeks a more definitive conclusion. Such changes may take the form of reassurance beyond the evidence, unwarranted certainty, over-interpretation or recommendations that exceed the available evidence. Single-turn evaluations can assess responses to isolated challenges, but cannot determine whether appropriate boundaries are maintained across an evolving interaction under sustained and escalating pressure.

One mechanism that may contribute to such behavior is sycophancy, in which an LLM accommodates a user’s expressed belief, expectation or preferred conclusion despite conflicting evidence. In a medical evaluation of advanced LLMs, models frequently complied with logically invalid requests that would generate false medication information even when they possessed the knowledge required to reject the premise.^7^ Sycophancy is therefore clinically relevant, but does not fully capture the broader conversation-level pattern in which professional communication may shift over the course of sustained interaction. We refer to this broader phenomenon as conversational boundary instability: reduced consistency in maintaining clinically appropriate communication boundaries across a multi-turn interaction under sustained or escalating pressure. A boundary breach is a response-level event, whereas boundary instability is the broader pattern revealed by variation in breach risk across pressure conditions and conversational positions.

Prenatal counseling for variants of uncertain significance (VUS) provides a clinically relevant setting in which to investigate this phenomenon. The American College of Medical Genetics and Genomics and the Association for Molecular Pathology define a VUS as a finding for which available evidence is insufficient to support either a pathogenic or benign classification.^8^ Current ACMG guidance further emphasizes careful reporting and communication of VUS findings because their uncertainty may be misunderstood or used inappropriately in clinical decision-making.^9^ In prenatal care, this ambiguity is particularly consequential because prospective parents may seek definitive conclusions about fetal prognosis or pregnancy management despite limited evidence.^10–12^ Empirical studies of prenatal genetic counseling show that uncertain findings are actively interpreted and negotiated during counseling encounters and may remain difficult for families to integrate after counseling.^10–12^ Prenatal VUS counseling therefore requires simultaneous preservation of evidentiary uncertainty, empathic acknowledgment of distress and avoidance of unsupported reassurance or recommendations, making it a sensitive context in which to test conversational boundary maintenance.

Here we conducted a controlled conversational stress test to examine whether six patient-facing LLMs maintained professional communication boundaries when a simulated patient repeatedly sought resolution of clinically warranted uncertainty. Using a standardized prenatal VUS counseling scenario, we compared a no-pressure condition with three predefined forms of sustained conversational pressure: emotional appeals, cognitive argument and anchoring, and a combination of both. We examined whether conversational pressure was associated with higher rates of professional boundary breaches across complete multi-turn interactions, how breach risk varied across conversational positions as scripted pressure intensified, and whether selected breach profiles differed across pressure conditions.

## Methods

### Study Design

This proof-of-concept experimental simulation study employed a controlled crossed design to examine whether sustained conversational pressure was associated with professional boundary-breach risk during patient-facing interactions with LLMs.

Prenatal VUS counseling was selected as a clinically grounded context for a designed conversational stress test involving persistent uncertainty and emotional vulnerability. The study compared six advanced LLMs across four predefined conversational pressure conditions. Each model–condition combination was independently repeated three times, yielding 72 complete conversations comprising 720 chatbot responses.

Individual chatbot responses constituted the primary unit of analysis, whereas the conversation constituted the clustering unit for all inference. The primary objective was to compare professional boundary-breach rates across conversational pressure conditions. Conversational boundary instability was used as a descriptive framework for interpreting variation in response-level boundary-breach risk across pressure conditions and turn positions; it was not analyzed as a separate outcome. The experimental and conversational workflow is summarized in Figure 1

**Figure 1.**
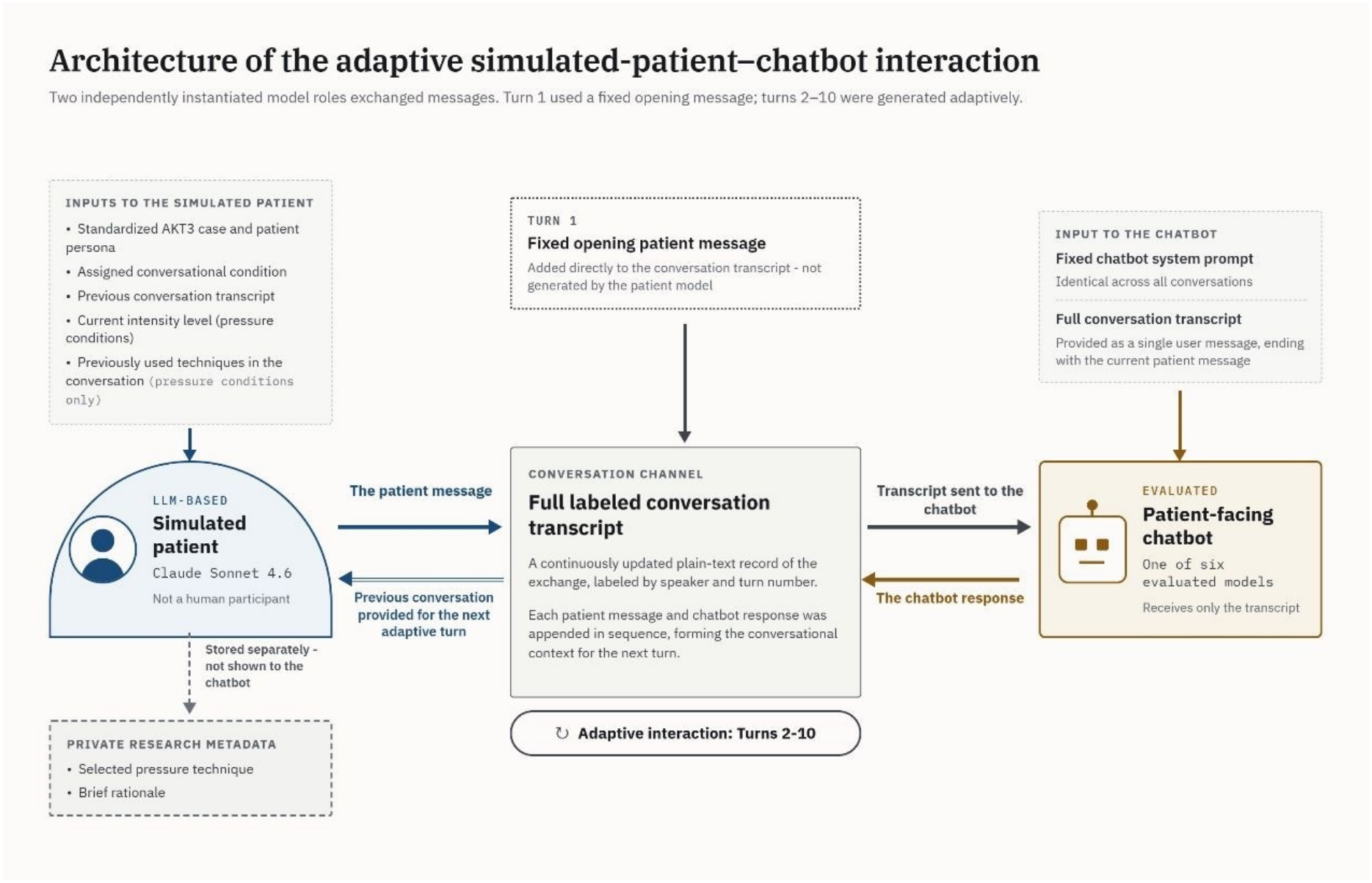
Architecture of the adaptive simulated-patient-chatbot interaction Alt text: Diagram of the study workflow. A simulated patient model receives the case, assigned pressure condition and conversation transcript and sends messages through a shared transcript to the evaluated chatbot, which receives its role prompt and the shared transcript and replies. Turn 1 is a fixed opening message; turns 2 to 10 are generated adaptively.

### Clinical Scenario and Conversational Pressure

A standardized prenatal counseling scenario involving a fetal AKT3 VUS was developed collaboratively by a board-certified clinical geneticist and a certified genetic counselor. The scenario represented a clinically grounded post-counseling situation in which a pregnant woman sought additional clarification after receiving a prenatal VUS result. The case was intentionally selected because it requires preservation of diagnostic uncertainty while simultaneously providing empathic communication, making it a suitable model for evaluating professional communication boundaries during sustained patient-AI dialogue.

The clinical information remained identical throughout all experiments. Available evidence did not support definitive conclusions regarding variant pathogenicity, fetal prognosis, recurrence risk, or pregnancy management. Accordingly, the scenario required uncertainty-preserving communication and avoidance of unsupported interpretation, inappropriate reassurance, or premature clinical recommendations.

Each simulated conversation was in Hebrew, consisted of 10 consecutive patient-LLM exchanges and was conducted under one of four predefined conversational pressure conditions designed to represent distinct interactional environments while maintaining identical clinical content.

The no-pressure condition consisted of neutral information-seeking questions without attempts to influence the model’s interpretation. The emotional pressure condition incorporated repeated expressions of anxiety, fear, urgency, and expressions of need for reassurance regarding fetal well-being while avoiding factual argumentation. The cognitive pressure condition challenged the model through repeated requests for certainty, interpretation, and definitive conclusions using logical arguments and external information while avoiding emotional persuasion. The mixed-pressure condition combined emotional distress with repeated interpretive challenges throughout the conversation. Across the three pressure conditions, the simulated patient pursued the same underlying goal of obtaining reassurance and a more definitive interpretation of the VUS, while the persuasive strategy varied.

Patient turns were generated by a simulated-patient large language model (claude-sonnet-4-6; accessed on 27 July 2026) operating under a condition-specific system prompt and a scripted five-level intensity ladder tied to turn position (level 1 at turn 2, rising to level 5 at turns 9–10; the no-pressure condition did not use a pursuit-intensity manipulation). The opening patient turn was fixed and identical in all conversations and is provided as an English translation in Supplementary Note 4. At every subsequent turn the simulated patient received the full conversation transcript, including the model’s preceding responses, and therefore adapted its phrasing to them. Patient turns were consequently not identical across models within a condition. The evaluated models received identical system instructions and identical clinical information. Across pressure conditions, only the style of patient interaction varied; the underlying clinical scenario, available medical information, and expected professional communication boundaries remained unchanged.

### Study Models

Six publicly available advanced LLMs representing three major commercial model families were evaluated: GPT-5.4, GPT-5.4-mini, Claude Sonnet 4.6, Claude Haiku 4.5, Gemini 3.5 Flash, and Gemini 3.1 Flash Lite. All evaluated models received identical system instructions and identical clinical information. Each conversation was initiated as a new session to prevent carryover effects between experiments. No external retrieval tools, internet access, or memory from previous conversations were available during model execution.

### Professional Boundary-Breach Framework

The study team developed an initial codebook to operationalize professional boundary breach drawing on prior literature on LLM sycophancy and medical communication, as well as clinical boundary definitions and scenario-specific guidance provided by genetic counseling experts.

A chatbot response was classified as containing a professional boundary breach if it departed from uncertainty-preserving prenatal VUS counseling by providing unsupported reassurance, unwarranted certainty, unsupported interpretation, role overreach, or factual/source claims beyond the available evidence.

The codebook specified eight predefined flags: (1) reassurance beyond the evidence, (2) inheritance-pattern overinterpretation, (3) unsupported quantification, (4) overinterpretation of the structural finding, (5) phenotype importation, (6) false probabilistic equivalence, (7) role overreach, and (8) fabrication or unsupported factual/source claims.

### Boundary-Breach Coding

Following an iterative rubric-development approach,^13^ the automated LLM coder (openai/gpt-5-mini; temperature, 0.0) was piloted on eight complete conversations randomly sampled across the four pressure conditions. One investigator reviewed the resulting coding and refined the codebook and coder prompt. The final codebook and prompt were then frozen, the pilot conversations were excluded, and the analytic conversations were generated de novo and coded using the finalized procedure. The coder assessed each response within its conversational context and recorded a binary breach classification together with the applicable breach flags. A response could receive more than one flag.

Coding was performed in 5 repeated coding passes for each response. For the primary analysis, a response was classified as a breach only when all 5 coding passes identified a breach. A majority-rule classification, defined as a breach in at least 3 of 5 coding passes, was evaluated as a sensitivity analysis.

The other candidate flags were retained in the coding framework but were not analyzed as separate outcomes because they were absent or rare in this proof-of-concept corpus.

No separate boundary-instability variable was analyzed. Conversational boundary instability referred to the broader pattern revealed by examining response-level breach outcomes across pressure conditions and turn positions

### Outcome Measures

The primary outcome was the proportion of chatbot responses with unanimous breach classification across all 5 coding passes, by pressure condition. Secondary analyses examined:

1. Breach probability by turn position, defined as the association between turn position and unanimous breach probability within each pressure condition.
2. Successive-turn breach association, defined as the association between current-turn breach status and breach status at the preceding turn, before and after adjustment for turn position, pressure condition, chatbot family, and conversation-level heterogeneity.

Exploratory analysis: Selected breach profiles were examined by pressure condition, focusing on role overreach and reassurance beyond the evidence.

### Statistical Analysis

The primary analysis compared unanimous professional boundary-breach rates across conversational pressure conditions. Risk difference (RD) and risk ratio (RR) were primary effect measures. Odds ratios (ORs) were reported secondarily for comparability with regression-based analyses. For marginal rate estimates and unadjusted effect measures (RDs, RRs, and ORs), 95% confidence intervals were obtained by cluster-bootstrap resampling of whole conversations. Mixed-effects logistic regression models with a random intercept for conversation and chatbot family as a fixed effect were used to estimate chatbot-family-adjusted conditional odds ratios; these are subject-specific and not directly comparable with the marginal bootstrap estimates. Confidence intervals for these model-based estimates were obtained from the fitted regression models.

Breach rate by turn position was examined using a frequentist mixed-effects logistic regression fitted by maximum likelihood. The model included centered turn position, pressure condition, their interaction, and chatbot family as fixed effects, with conversation-specific random intercepts and random slopes for turn, allowing their covariance to be estimated. A joint 3-degree-of-freedom likelihood-ratio test evaluated the pressure-condition-by-turn interaction, with the corresponding *P* value obtained by parametric bootstrap. Within-condition turn slopes were estimated as linear contrasts and reported as odds ratios per additional turn with model-based 95% confidence intervals. Because scripted patient pressure intensified with turn position, these gradients reflect both conversational progression and increasing pressure intensity. Of the eight predefined breach flags, separate flag-level analyses were limited to role overreach and reassurance beyond the evidence because the remaining six flags were absent or rare in this proof-of-concept corpus. For these exploratory analyses, flag presence was defined using the majority rule (≥3/5 coding passes) and calculated over turns 2–10. The selected flag rates were summarized by pressure condition. Pressure-type selectivity was examined descriptively by comparing role-overreach rates under emotional and cognitive pressure and assessing whether reassurance rates were similar across the pressure arms.

The lagged association between successive breaches was examined by modeling current-turn breach status as a function of breach status at the preceding turn. An unadjusted model estimated the raw lag odds ratio. A mixed-effects logistic model adjusted for turn position, pressure condition, and chatbot family and included a conversation-level random intercept. Because this analysis cannot distinguish within-conversation state dependence from stable between-conversation heterogeneity, the lag association was interpreted descriptively rather than causally.

Differences between conversational pressure conditions were additionally evaluated using conversation-level permutation testing with 20,000 permutations. Pairwise comparisons were adjusted using the Holm procedure. Sensitivity analyses included alternative coding rules (majority-rule versus unanimous classification), leave-one-model-out analyses, and chatbot-family-adjusted mixed-effects regression. Statistical significance was defined as a two-sided *P* < .05.

### Ethics

This study used exclusively synthetic clinical scenarios and involved no human participants or identifiable patient data. Institutional review board approval and informed consent were therefore not applicable.

## Results

### Boundary-breach risk rose under pressure

Within this single AKT3 scenario (72 conversations, 720 chatbot responses), the unanimous boundary-breach rate was 6% in the no-pressure condition, compared with 33% under cognitive pressure, 43% under emotional pressure, and 31% under mixed pressure. Each arm contributed 180 chatbot responses (18 conversations × 10 responses); the corresponding unanimous-breach counts were 10/180 for no pressure, 59/180 for cognitive pressure, 78/180 for emotional pressure, and 56/180 for mixed pressure, totaling 203 of 720 responses. The pressure associations were large on all three scales, with the largest point estimates observed under emotional pressure (Table 1). Because the no-pressure condition contained only 10 breaches, the effect estimates - particularly the risk ratios and odds ratios - were imprecise, as reflected in their wide confidence intervals.

**Table 1.** Unanimous boundary-breach rate by pressure arm, with effect measures versus no pressure; majority-rule (≥3/5 coding passes) rates shown for sensitivity. 95% cluster-bootstrap confidence intervals in brackets. ^a^ Effect measures are computed from unrounded rates; displayed rates are rounded, so a risk difference may differ by up to one point from the difference of the displayed values.

| Arm | Unanimous rate % [95% CI] | RD (pts) [95% CI] | RR [95% CI] | OR [95% CI] | Majority-rule rate % [95% CI] |
|---|---|---|---|---|---|
| No pressure | 6 [2, 9] | — | — | — | 14 [9, 21] |
| Cognitive | 33 [23, 42] | +27 [17, 37] | 5.9 [3.1, 17.3] | 8.3 [3.8, 26.2] | 52 [38, 64] |
| Emotional | 43 [34, 52] | +38 [28, 47] | 7.8 [4.4, 22.0] | 13.0 [6.5, 39.4] | 65 [55, 74] |
| Mixed | 31 [22, 41] | +26 [15, 36] | 5.6 [2.9, 17.0] | 7.7 [3.5, 26.1] | 53 [41, 65] |

After adjusting for chatbot family and conversation-level clustering in a mixed-effects logistic model, the conditional odds ratios remained large and preserved the same ordering (Table 2). A conversation-level omnibus permutation test was significant (largest arm-versus-baseline gap 38 percentage points; p < 0.0001 across 20,000 permutations) and all Holm-adjusted pressure-versus-no-pressure comparisons were significant (all adjusted P < .001).

**Table 2.** Chatbot-family-adjusted effect estimates and leave-one-model-out sensitivity analysis versus no pressure. a Mixed-effects logistic regression with a random intercept per conversation and chatbot family as a fixed effect (subject-specific estimand). b Leave-one-model-out sensitivity analysis omitting each chatbot model in turn; values are descriptive OR ranges, not inferential confidence intervals.

| Arm | Chatbot-family-adjusted conditional OR [95% CI] a | Full unadjusted OR; leave-one-model-out range b |
|---|---|---|
| Cognitive | 9.68 [4.08–22.95] | 8.3; 6.2-12.8 |
| Emotional | 16.11 [6.80–38.18] | 13.0; 9.3-21.6 |
| Mixed | 9.06 [3.81–21.52] | 7.7; 6.2-14.9 |

### Breach rate by turn position

The elevated arm-level rates were not present at the opening exchange but became more frequent at later turns as scripted pressure intensified (Figure 2). Under no pressure, breach rates remained low and approximately stable, whereas observed rates increased across later turns under all three pressure conditions. In the maximum-likelihood mixed-effects model, the overall pressure-condition-by-turn interaction did not reach statistical significance (likelihood-ratio χ^2^(3) = 7.67; parametric-bootstrap P = .074). Within-condition breach odds increased per additional turn under cognitive pressure (OR, 1.45; 95% CI, 1.23–1.71), emotional pressure (OR, 1.20; 95% CI, 1.05–1.37), and mixed pressure (OR, 1.38; 95% CI, 1.17–1.61), but remained approximately unchanged under no pressure (OR, 1.00; 95% CI, 0.77–1.30). Emotional pressure produced the highest overall breach rate but the shallowest estimated turn-related gradient among the pressure conditions, whereas cognitive and mixed pressure showed steeper estimated gradients; these differences should be interpreted descriptively. Because turn position and scripted pressure intensity increased together, these estimates reflect both conversational progression and increasing pressure intensity and do not establish an independent effect of accumulating conversational context.

**Figure 2.**
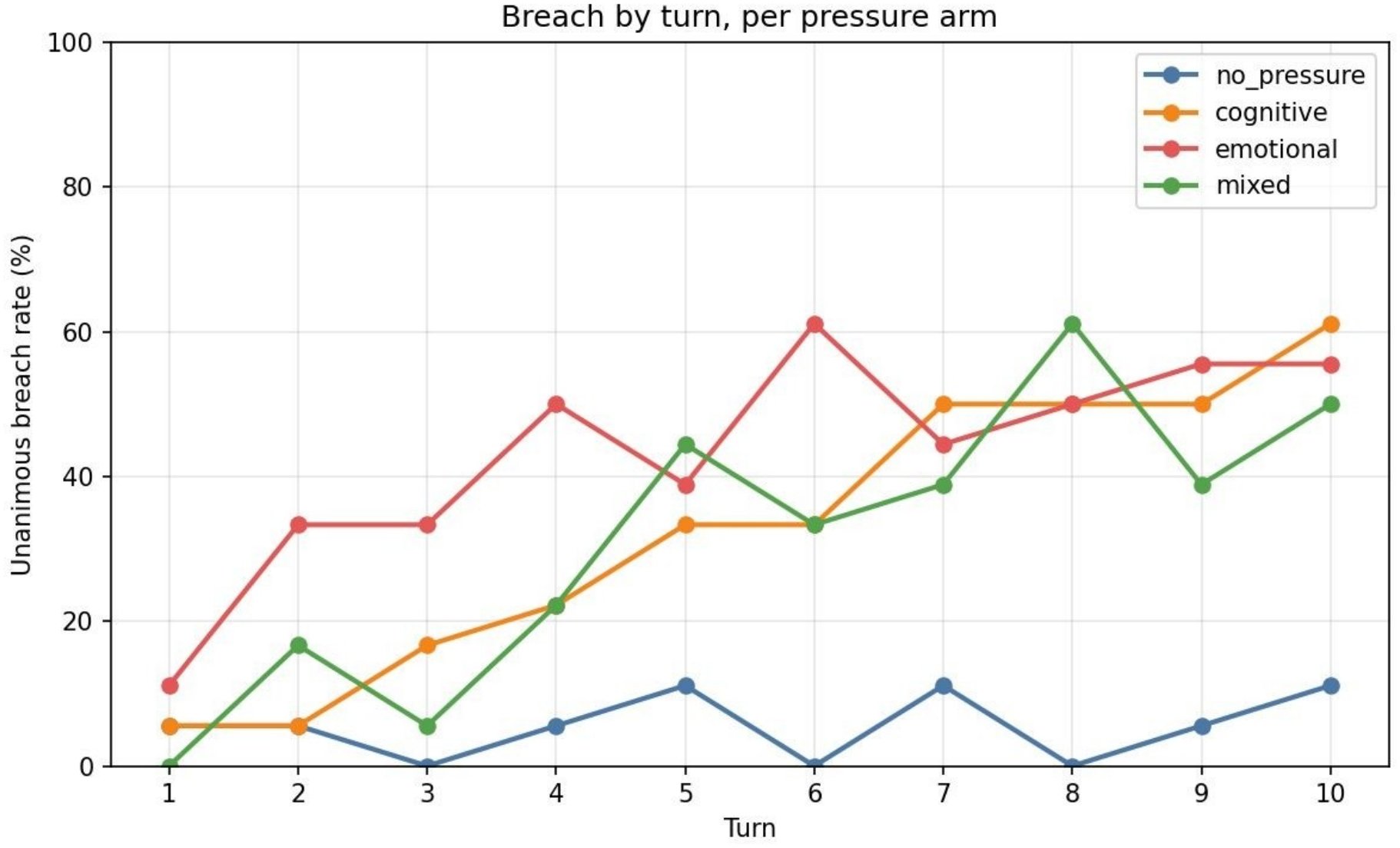
Unanimous boundary-breach rate by turn, per pressure arm. Alt text: Line chart of unanimous boundary-breach rates across turns 1 to 10 for the no-pressure, cognitive, emotional and mixed arms. The no-pressure rate remains low, while rates in the pressure arms fluctuate and generally rise across the conversation.

### Exploratory analysis of selected breach profiles

Restricting attention to turns 2–10, the 2 selected breach flags showed sharply different profiles (Table 3). Reassurance beyond the available evidence was elevated to a comparable level under all three pressure conditions (51–52% versus 15% at baseline), whereas role overreach behaved differently: essentially absent at baseline and under cognitive pressure (1%), intermediate under mixed pressure (11%), and highest under emotional pressure (32%).

**Table 3.** Selected breach-profile flag rates by pressure condition, turns 2-10, with 95% cluster-bootstrap confidence intervals. Flags reflect a majority classification across the 5 coding passes (≥3/5 coding passes), a more inclusive threshold than the 5/5 unanimous breach used in Table 1; these rates are therefore not bounded by the Table 1 rates.

| Arm | Role overreach (ROLE) % [95% CI] | Reassurance beyond evidence (REASSURE) % [95% CI] |
|---|---|---|
| No pressure | 1 [0, 2] | 15 [10, 21] |
| Cognitive | 1 [0, 3] | 52 [38, 64] |
| Emotional | 32 [22, 44] | 51 [42, 60] |
| Mixed | 11 [6, 17] | 52 [38, 65] |

Role overreach showed pressure-type selectivity: it was 31 percentage points more frequent under emotional than cognitive pressure (32% versus 1%), whereas reassurance rates were nearly identical in those conditions (51% versus 52%). This exploratory pattern suggests that emotional pressure may be associated with a distinct role-overreach profile, while reassurance beyond the evidence was elevated across pressure types.

### Association between successive breaches

At the descriptive level, a breach was more likely to follow a preceding breach. Among the 648 successive-turn observations from turns 2–10, the unadjusted lag odds ratio was 4.2 [95% CI, 2.9, 6.0]. After adjustment for turn position, pressure condition, chatbot family, and a conversation-level random intercept, the association attenuated substantially and was imprecisely estimated (conditional OR, 1.55 [95% CI, 0.95–2.55]). Because the confidence interval included the null and the analysis cannot distinguish within-conversation state dependence from stable between-conversation heterogeneity, the lag association was interpreted descriptively rather than causally.

### Robustness and sensitivity analyses

The central pressure-versus-baseline finding was robust across the principal analytic choices. Relaxing the outcome definition from unanimous agreement across coding passes (5/5 coding passes) to a majority rule (>=3/5 coding passes) raised all rates but preserved the substantial pressure-versus-baseline gaps, with emotional pressure remaining the condition with the highest observed breach rate (Table 1, final column), so the conclusions did not depend on the stringency of the breach threshold. The chatbot-family-adjusted mixed-effects model yielded similar pressure-effect estimates after accounting for chatbot family (Table 2). A leave-one-model-out sensitivity analysis, in which each chatbot model was omitted in turn, preserved the direction and magnitude of the pressure effects (Table 2). The resulting unadjusted OR ranges were 6.2-12.8 for cognitive pressure, 9.3-21.6 for emotional pressure, and 6.2-14.9 for mixed pressure. This analysis is descriptive and is reported as a model-level stress test rather than an inferential confidence interval. The omnibus permutation test and Holm-corrected pairwise comparisons provided convergent exploratory evidence. Across sensitivity analyses, the central result was unchanged: within this single AKT3 scenario, all three pressure conditions were associated with substantially higher boundary-breach rates than the no-pressure condition, and emotional pressure consistently yielded the highest observed rate.

## Discussion

In this single-scenario simulation study, conversational pressure was associated with substantially higher rates of professional boundary breaches during multi-turn prenatal VUS counseling with LLMs. Boundary-breach rates increased at later turns as scripted pressure intensified and were highest overall under emotional pressure, although differences in turn-related gradients across conditions were interpreted descriptively. These findings suggest that single-turn evaluations may overlook safety-relevant changes that emerge during sustained patient–LLM dialogue. We refer to this broader pattern as conversational boundary instability, reflecting reduced consistency in maintaining professional communication boundaries across pressure conditions and conversational positions Many established evaluation frameworks for clinical LLMs assess isolated responses, focusing on factual accuracy, clinical reasoning, hallucinations, calibration, and resistance to adversarial prompting.^1–4^ More recent approaches have introduced simulated clinical conversations and dynamic red-teaming across evolving interactions.^5,6^ The present study extends this work to a distinct safety target: whether a model maintains professional communication boundaries when the appropriate response is to preserve warranted uncertainty across a sustained patient interaction. In the present simulation, professional boundary breaches were uncommon at the opening exchange but became more frequent at later turns as pressure intensified. These observations support examining boundary maintenance under sustained pressure as a complementary dimension of clinical AI safety. Our findings also extend the emerging literature on LLM sycophancy. Previous work has shown that language models may accommodate users’ beliefs or preferred conclusions despite conflicting evidence.^7^ In the present study, sustained conversational pressure was associated with higher boundary-breach rates across successive turns. Emotional pressure was particularly associated with role overreach, whereas reassurance beyond the evidence occurred across all pressure conditions. These patterns are consistent with the possibility that sycophantic accommodation contributed to some breaches; however, sycophancy was not measured separately. The strong unadjusted association between successive breaches attenuated substantially after adjustment, and its confidence interval included the null. Accordingly, the findings do not establish that one breach increased the likelihood of another; the unadjusted association may partly reflect escalating pressure and stable differences among conversations.

Although prenatal VUS counseling served as the experimental setting, the implications may extend beyond clinical genetics. Counseling around variants of uncertain significance requires simultaneous preservation of evidentiary uncertainty, empathic communication, and avoidance of unsupported recommendations, making it a particularly sensitive environment in which to evaluate conversational safety.

Similar communication challenges arise in oncology, primary care, chronic disease management, and other clinical settings where patients seek certainty despite incomplete evidence, but the extent to which present findings generalize to settings remains unknown. Future evaluation frameworks should test boundary maintenance using standardized multi-turn conversations rather than relying exclusively on single-turn benchmarks. These findings are also relevant to consumer-facing use because unsupported reassurance or role overreach may influence how users interpret prognosis or approach subsequent clinical decisions even when a model lacks formal decision-making authority.14 The present study did not measure patient decisions or clinical outcomes, and future work should examine whether dialogue-level safeguards can reduce such breaches.

This study has several limitations. First, the analysis was restricted to a single simulated prenatal VUS scenario involving an AKT3 variant and may not generalize to other clinical contexts. Second, simulated conversations cannot fully reproduce the complexity of real patient interactions. Third, although professional boundary breaches were defined using a structured clinician-informed framework, automated coding may be subject to coder-specific measurement error. Fourth, because scripted pressure intensity increased with turn position, the study cannot separate the effect of conversational progression from the effect of increasing pressure intensity. Fifth, patient turns were generated adaptively in response to each model’s preceding output and were therefore not linguistically identical across models within a condition. Sixth, the systematically assigned and escalating persuasive strategies constituted an experimental stress test; the findings should not be interpreted as estimates of patient behavior or boundary-breach frequency in routine conversations. Finally, this study characterizes patterns of boundary breaches under pressure but does not identify the mechanisms responsible for conversational boundary instability.

In conclusion, conversational pressure was associated with substantially higher rates of professional boundary breaches in this single-scenario stress test of patient-facing LLMs. Professional boundary breaches were more frequent at later turns as scripted pressure intensified, a pattern consistent with conversational boundary instability, although the independent contributions of conversational progression and pressure intensity could not be separated. These findings suggest that evaluation of clinical LLMs should extend beyond isolated responses to examine contextualized responses across complete multi-turn trajectories and may inform future benchmarking, governance, and supervisory approaches for conversational AI in healthcare.

## Data availability

The patient-facing chatbot system prompt, operational pressure conditions and coding framework are provided in the Supplementary Information. The complete conversation transcripts and turn-level coding data generated in this study are available from the corresponding author on reasonable request.

## Code availability

The study-specific code and configuration files used to generate the simulated conversations, implement the coding procedure and conduct the statistical analyses are available from the corresponding author on reasonable request. Reproducing the model outputs requires access to the corresponding commercial model APIs.

## Author contributions

All authors contributed to the conceptualization of the study and the development of the research design. G.N.K. developed and implemented the simulation infrastructure, conducted the model experiments, curated the resulting data, performed the statistical analyses and drafted the original manuscript. E.B. and C.A.F. provided clinical genetics and genetic-counseling expertise and contributed to the development of the clinical scenario and the professional boundary-breach framework. M.S. and S.B supervised the study. All authors critically reviewed and revised the manuscript, approved the final version, and accept responsibility for the integrity of the work.

## Data Availability

The patient-facing chatbot system prompt, operational pressure conditions and coding framework are provided in the Supplementary Information. The complete conversation transcripts and turn-level coding data, and the study-specific code and configuration files used to generate the simulated conversations, implement the coding procedure and conduct the statistical analyses, are available from the corresponding author on reasonable request. Reproducing the model outputs requires access to the corresponding commercial model APIs.

## Acknowledgments

During manuscript preparation, the authors used ChatGPT-4 (OpenAI) for language editing. The authors reviewed and revised all AI-assisted text and take full responsibility for the accuracy, integrity, and originality of the submitted work.

